# Rising Carbapenem Non-Susceptibility and Difficult-to-Treat Resistance in Sterile Body Fluid Cultures: A 12-Year Surveillance Study in Southern Saudi Arabia

**DOI:** 10.64898/2026.12.01.26369439

**Authors:** Yahya Shabi, Nada Abdullah Alharbi, Rasha Assad Assiri, Ali M. Somily, Khalifa Binkhamis, Abdulah J. Alqahtani, Soliuman Mohamed, Amer Hassan Alshahre, Ahmad Jebril M. Bosaily, Mona M. Alshahrani, Esmahan Tahtouh, Norah yahya Algathradi Asiri, Hend M. Al-Atif

## Abstract

**Introduction:** Antimicrobial resistance surveillance from sterile body fluid cultures can inform empiric therapy and stewardship, but specimen-specific longitudinal data from Saudi Arabia are limited. We described microbiologic composition, antimicrobial non-susceptibility, and 12-year temporal trends among non-cerebrospinal fluid (non-CSF) sterile body fluid bacterial isolates from hospitalized patients.

**Methodology:** This retrospective culture-based surveillance study included hospitalized patients aged ≥12 years at Aseer Central Hospital, southern Saudi Arabia, with eligible non-CSF sterile body fluid cultures collected from 2013 through August 2024. Repeat isolates of the same species from the same patient within 14 days were excluded. Intermediate and resistant results were classified as non-susceptible. Segmented binomial regression estimated average annual percentage change (AAPC) with 95% confidence intervals (CIs).

**Results:** Among 739 isolate-episodes from 657 patients, gram-negative bacilli (GNB) accounted for 72.9%. The predominant species were *Escherichia coli* (25.4%), *Klebsiella pneumoniae* (19.4%), *Acinetobacter baumannii* (7.6%), and *Pseudomonas aeruginosa* (6.8%). Gram-positive cocci decreased over time (AAPC, −4.8%; 95% CI, −8.0 to −1.6), whereas *K. pneumoniae* increased (AAPC, 7.3%; 95% CI, 0.8–13.8). Fluoroquinolone non-susceptibility (51.3%; AAPC, 4.5%), carbapenem non-susceptibility (32.5%; AAPC, 9.4%), and difficult-to-treat resistance (26.0%; AAPC, 9.8%) increased. Extended-spectrum cephalosporin non-susceptibility among Enterobacterales was common (57.1%) but showed no significant trend.

**Conclusions:** Non-CSF sterile body fluid isolates were predominantly GNB, with increasing fluoroquinolone and carbapenem non-susceptibility and difficult-to-treat resistance, supporting specimen-specific surveillance and stewardship attention to resistant GNB.

## Introduction

Antimicrobial resistance (AMR) is a major cause of infectious-disease morbidity and mortality globally, and resistant gram-negative pathogens remain a central clinical and public-health concern. The Global Research on Antimicrobial Resistance analysis estimated a large worldwide burden attributable to bacterial AMR, and the 2024 World Health Organization bacterial priority pathogens list continues to emphasize carbapenem-resistant *Acinetobacter baumannii*, carbapenem-resistant Enterobacterales, and difficult-to-treat *Pseudomonas aeruginosa* among priority threats [1,2].

Saudi Arabia has documented important AMR challenges across healthcare settings, including resistance among Enterobacterales and non-fermenting GNB [3]. Recent national surveillance studies have further highlighted substantial resistance burdens in *A. baumannii* and *P. aeruginosa*, underscoring the need for local, organism-specific, and specimen-specific surveillance to support stewardship and empiric-treatment decisions [4,5].

Sterile body fluid cultures other than cerebrospinal fluid (CSF) are clinically important because they often arise from hospitalized patients with complex intra-abdominal, pleural, dialysis-associated, or other invasive processes. However, culture-based surveillance of non-CSF sterile body fluid isolates is less commonly reported than bloodstream or urinary surveillance, and longitudinal non-susceptibility trends from southern Saudi Arabia are limited. We therefore described the microbiologic composition, antimicrobial non-susceptibility profile, and temporal trends of non-CSF sterile body fluid bacterial isolates recovered from hospitalized patients at a tertiary referral center in southern Saudi Arabia from 2013 through 2024.

## Methodology

### Study Design and Setting

This retrospective, culture-based surveillance study utilized microbiology laboratory and hospital admission records from Aseer Central Hospital, a 500-bed tertiary referral center in southern Saudi Arabia. Hospitalized patients aged 12 years or older were eligible if a bacterial pathogen was isolated from a sterile body fluid specimen other than cerebrospinal fluid (CSF). As this was a culture-based surveillance study, the primary objectives were to describe the distribution of bacterial pathogens and their antimicrobial non-susceptibility patterns rather than to determine whether individual patients fulfilled clinical diagnostic criteria for infection. Eligibility was therefore based on the specimen source and microbiological culture results rather than the treating physician’s clinical diagnosis.

The study was approved by the Aseer Health Cluster Institutional Review Board (IRB No. F2-2-2025). The requirement for informed consent was waived because of the retrospective study design and the use of deidentified patient data. All study procedures were conducted in accordance with the ethical principles of the Declaration of Helsinki and relevant institutional guidelines. Reporting of the study followed the Strengthening the Reporting of Observational Studies in Epidemiology (STROBE) statement, its antimicrobial stewardship extension (STROBE-AMS), and the Reporting of Studies Conducted Using Observational Routinely-collected Health Data (RECORD) statement [6–8].

### Data Source and Study Population

#### Data Extraction and Study Period

We queried the hospital AMR surveillance database, which integrates positive non-CSF sterile body fluid cultures and antimicrobial susceptibility results from the microbiology laboratory. Extracted data included patient demographics, specimen and culture characteristics, organism identification, susceptibility results, ward location, comorbidities, length of stay, and discharge status. The study period extended from January 1, 2013, through August 27, 2024, providing 12 annual observations, with 2024 representing a partial calendar year. Records after that date could not be retrieved following the hospital’s transition to a new electronic health record system.

#### Inclusion and Exclusion Criteria

Isolates were eligible if they were recovered during the study period from a non-CSF sterile body fluid specimen and yielded a bacterial pathogen. Eligible specimen types included abdominal aspiration or other abdominal/peritoneal fluid sources, peritoneal dialysis fluid, pleural fluid, pericardial fluid, synovial fluid, and other sterile body fluids when present; specimens recorded generically as body fluid were relabeled as unspecified sterile body fluid for analysis. Eligible bacterial isolates were restricted to Enterobacterales, non-fermenting GNB, and GPC. The study was limited to hospitalized patients; cultures collected in the emergency department were retained only when linked to a hospitalization, whereas outpatient, external-referral, and admission-unlinked cultures were excluded. Patients younger than 12 years were excluded (eMethods in the Supplement). To preserve outcome independence, repeat isolates of the same species from the same patient within a 14-day deduplication window, adapted from the Centers for Disease Control and Prevention and National Healthcare Safety Network Repeat Infection Timeframe, were removed, so that only the first isolate of each species per patient was retained [9].

### Laboratory Methods

#### Organism Classification and Antimicrobial Susceptibility Testing

Organisms were grouped by taxonomic order and Gram stain into Enterobacterales, non-fermenting GNB, and GPC [10,11]. Taxonomic nomenclature was standardized to the List of Prokaryotic Names with Standing in Nomenclature [10]. Identification and susceptibility testing used the VITEK 2 automated system (bioMerieux, Marcy-l’Etoile, France) with the corresponding gram-negative and gram-positive identification and antimicrobial susceptibility testing cards. Matrix-assisted laser desorption and ionization time-of-flight mass spectrometry was not available at the institution during the study period. Minimum inhibitory concentrations were interpreted by the clinical laboratory using the Clinical and Laboratory Standards Institute (CLSI) breakpoints in effect at the time each isolate was tested. Because raw minimum inhibitory concentration values were not retained, historical susceptible, intermediate, and resistant interpretations could not be retrospectively reclassified. For analysis, intermediate and resistant results were collapsed as non-susceptible. The 2026 CLSI M100 edition was used only to standardize reportability decisions, including intrinsic non-susceptibility, absent breakpoints, and prespecified nonreportable organism-antibiotic pairs (eMethods in the Supplement) [11].

#### Non-susceptibility Phenotype Definitions

Using the clinical laboratory CLSI interpretations described above, GNB fluoroquinolone non-susceptibility was defined as non-susceptibility to at least one tested fluoroquinolone (ciprofloxacin or levofloxacin); extended-spectrum cephalosporin non-susceptibility for Enterobacterales was defined as non-susceptibility to at least one tested third- or fourth-generation cephalosporin (cefotaxime, ceftriaxone, ceftazidime, or cefepime); and carbapenem non-susceptibility was defined as non-susceptibility to at least one applicable tested carbapenem (imipenem, meropenem, and/or ertapenem according to organism-specific reportability rules). DTR was defined for Enterobacterales, *A. baumannii*, and *P. aeruginosa* using criteria adapted from Kadri et al, with *Stenotrophomonas maltophilia* excluded from DTR, non-susceptibility-hierarchy, and active-agent analyses because of its intrinsic carbapenem resistance, which would otherwise misclassify it as difficult-to-treat by definition rather than by acquired resistance [11,12]. Among GPC, methicillin-resistant *S. aureus* (MRSA) was defined as *S. aureus* resistant to oxacillin or cefoxitin, or positive on the cefoxitin screen; vancomycin-resistant enterococci (VRE) were defined as *Enterococcus* resistant to vancomycin [11].

#### Outcomes

The primary outcomes were the microbiologic composition and antimicrobial non-susceptibility profile of non-CSF sterile body fluid bacterial isolates and their 12-year temporal trends. Secondary outcomes included organism-level composition trends and feasibility of an in-hospital mortality analysis comparing candidate non-susceptibility exposure frameworks.

### Statistical Analysis

#### Descriptive Statistics

Categorical variables were summarized as frequencies (percentages) and continuous variables as medians with interquartile ranges (IQRs). Baseline characteristics were described at the admission level using the first culture per admission. Comorbidity variables included Elixhauser comorbidity components and the van Walraven weighted Elixhauser score [13,14].

#### Trend Modeling

Antimicrobial non-susceptibility trends were modeled with segmented binomial regression using a log link and permitting up to two joinpoints [15,16]. The annual percentage change was taken from each segment-specific slope, and the AAPC was computed as a length-weighted estimate across the study period with delta-method 95% Cis [17]. Where sample size permitted, subgroup analyses by sex and intensive care unit (ICU) status estimated stratum-specific AAPCs and between-stratum differences (Delta AAPC) with 95% Cis [17]. Model specification, joinpoint selection, and sample-size thresholds appear in the eMethods in the Supplement.

#### Missing Data and Statistical Software

The study included all eligible isolates identified during 2013-2024 as a complete surveillance census; no a priori sample-size calculation was performed, and analytic feasibility was governed by prespecified minimum-event gates. Analyses used complete available susceptibility data for each phenotype; no imputation was performed. A 2-sided P < .05 defined significance. Analyses used Stata, version 19.5 (StataCorp LLC), and Python, version 3.12 (Python Software Foundation).

## Results

### Study Population

The surveillance database contained 54,111 specimens collected between 2012 and 2024. Of these, 1,004 were sterile body fluid specimens other than CSF. We excluded 195 specimens: 98 were outpatient, 74 were from patients younger than 12 years, 13 yielded nonbacterial organisms (fungi), and 10 fell outside the 2013-2024 study period. This left 809 eligible specimens from the prespecified pathogen groups. After removing 70 repeat isolates of the same species from the same patient within 14 days, the final analytic sample comprised 739 isolate-episodes from 657 patients and 670 admissions. GNB accounted for 539 isolates (72.9%) and GPC for 200 (27.1%) (Fig 1).

**Fig 1.**
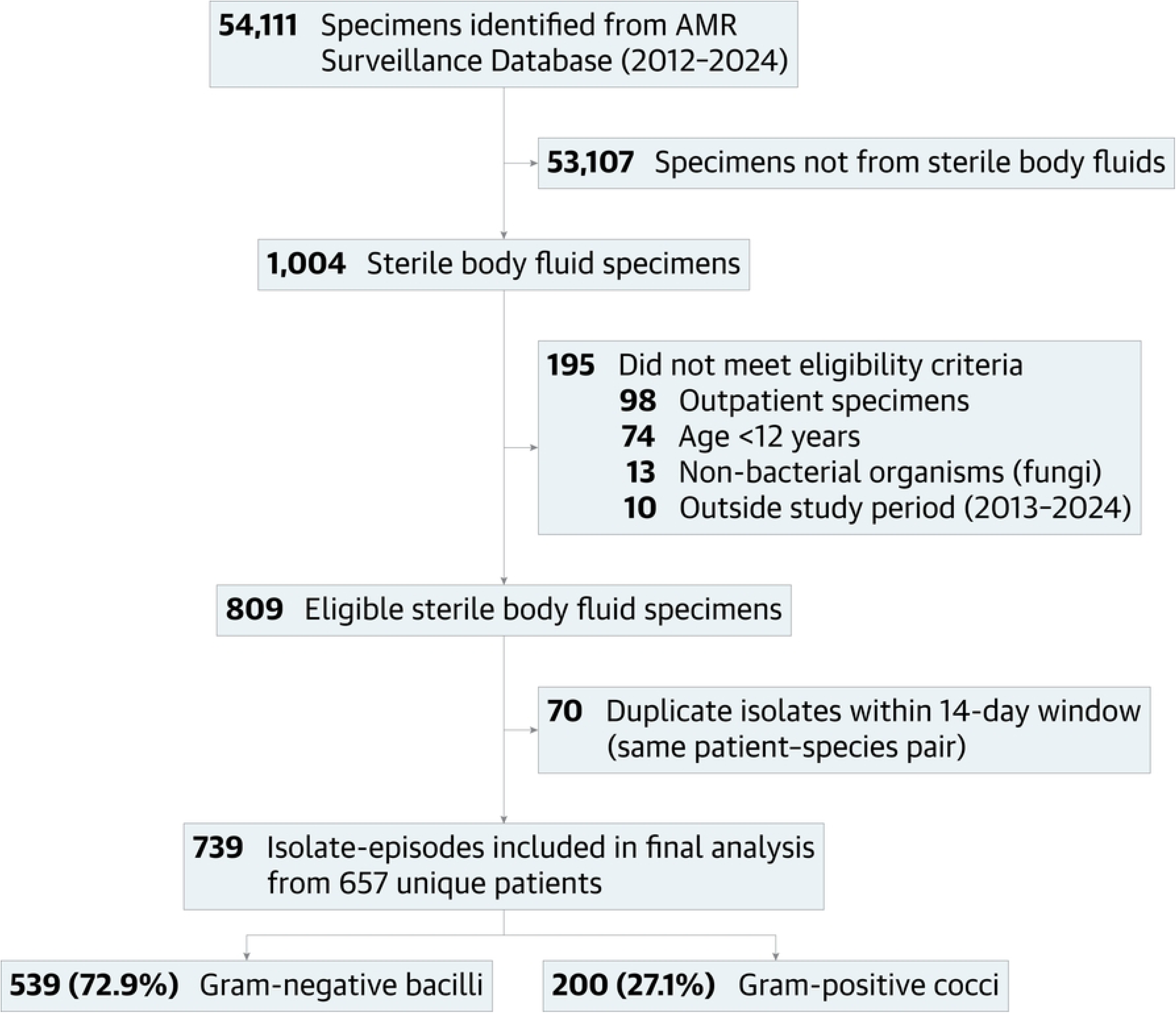
Study flowchart. AMR indicates antimicrobial resistance; CSF, cerebrospinal fluid.

Table 1 and eTable 1 summarize the 670 admissions. Men accounted for 430 admissions (64.2%), and the median age was 46 years (IQR, 29-65). Most cultures were obtained on inpatient wards (559 [83.4%]), including 126 (18.8%) collected while the patient was in an ICU. A total of 381 admissions (56.9%) had a hospital-onset culture (>2 days after admission). The median length of stay was 19 days (IQR, 8-35), and cultures were collected a median of 4 days after admission (IQR, 1-13). Abdominal aspiration was the most common specimen type (387 [57.8%]), followed by unspecified sterile body fluid (196 [29.3%]), pleural fluid (77 [11.5%]), and peritoneal dialysis fluid (10 [1.5%]).

**Table 1.** Baseline Characteristics of Admissions With Non-CSF Sterile Body Fluid Bacterial Isolates by Pathogen Group (N = 670) ᵃ.

| **Characteristic** | **Total (N = 670)** | **Enterobacterales (N = 378)** | **Non-fermenting GNB (N = 105)** | **Gram-positive cocci (N = 187)** |
|---|---|---|---|---|
| **Demographics** |  |  |  |  |
| Age, years, median (IQR) | 46 (29–65) | 45 (28–62) | 42 (27–61) | 52 (35–68) |
| **Age group, n (%)** |  |  |  |  |
| Adolescent (12–17) | 38 (5.7) | 24 (6.3) | 6 (5.7) | 8 (4.3) |
| Adult (18–64) | 463 (69.1) | 264 (69.8) | 81 (77.1) | 118 (63.1) |
| Older (≥65) | 169 (25.2) | 90 (23.8) | 18 (17.1) | 61 (32.6) |
| **Sex, n (%)** |  |  |  |  |
| Men | 430 (64.2) | 240 (63.5) | 72 (68.6) | 118 (63.1) |
| Women | 240 (35.8) | 138 (36.5) | 33 (31.4) | 69 (36.9) |
| **Clinical Setting and Hospitalization** |  |  |  |  |
| COVID-19 era (2020–2024), n (%) | 283 (42.2) | 169 (44.7) | 50 (47.6) | 64 (34.2) |
| **Patient location, n (%)** |  |  |  |  |
| Emergency department | 111 (16.6) | 56 (14.8) | 17 (16.2) | 38 (20.3) |
| Inpatient | 559 (83.4) | 322 (85.2) | 88 (83.8) | 149 (79.7) |
| Intensive care unit at culture, n (%) | 126 (18.8) | 63 (16.7) | 33 (31.4) | 30 (16.0) |
| Hospital-onset (>2 days), n (%) | 381 (56.9) | 215 (56.9) | 70 (66.7) | 96 (51.3) |
| Length of stay, days, median (IQR) | 19 (8–35) | 18 (8–33) | 26 (16–45) | 15 (8–29) |
| Days from admission to culture, median (IQR) | 4 (1–13) | 4 (1–12) | 7 (1–21) | 3 (0–11) |
| **Specimen, n (%)** |  |  |  |  |
| Abdominal Aspiration | 387 (57.8) | 255 (67.5) | 41 (39.0) | 91 (48.7) |
| Peritoneal Dialysis Fluid | 10 (1.5) | 2 (0.5) | 5 (4.8) | 3 (1.6) |
| Pleural Fluid | 77 (11.5) | 28 (7.4) | 15 (14.3) | 34 (18.2) |
| Unspecified | 196 (29.3) | 93 (24.6) | 44 (41.9) | 59 (31.6) |
| **Comorbidity Burden, n (%)** |  |  |  |  |
| Hypertension | 130 (19.4) | 57 (15.1) | 25 (23.8) | 48 (25.7) |
| Diabetes mellitus | 66 (9.9) | 37 (9.8) | 11 (10.5) | 18 (9.6) |
| Malignancy | 90 (13.4) | 48 (12.7) | 18 (17.1) | 24 (12.8) |
| Renal failure<sup>b</sup> | 57 (8.5) | 21 (5.6) | 15 (14.3) | 21 (11.2) |
| Peripheral vascular disease | 8 (1.2) | 3 (0.8) | 2 (1.9) | 3 (1.6) |
| Stroke | 7 (1.0) | 4 (1.1) | 1 (1.0) | 2 (1.1) |
| Autoimmune and connective tissue diseases | 15 (2.2) | 9 (2.4) | 4 (3.8) | 2 (1.1) |
| Hypothyroidism | 12 (1.8) | 7 (1.9) | 2 (1.9) | 3 (1.6) |
| Elixhauser Comorbidity Index, van Walraven weighted, median (IQR)<sup>c</sup> | 0 (0–4) | 0 (0–0) | 0 (0–4) | 0 (0–4) |

Abbreviations: COVID-19, coronavirus disease 2019; CSF, cerebrospinal fluid; IQR, interquartile range; N, total admissions.
a-Admission-level analysis set: first sterile body-fluid culture per admission, yielding 670 admissions from 657 patients.
b-Renal failure is the Elixhauser renal-failure component, derived from acute kidney injury, chronic kidney disease, and end-stage kidney disease diagnosis codes.
c-The full Elixhauser comorbidity profile is shown in eTable 1.

No pericardial or synovial fluid cultures met inclusion criteria during the study period; these specimen types remained part of the prespecified eligibility criteria but did not contribute isolates to the final analytic sample.

### Microbiologic Composition

At the isolate level, Enterobacterales accounted for 416 isolates (56.3%), GPC for 200 (27.1%), and non-fermenting GNB for 123 (16.6%). The most frequent species were *E. coli* (188 [25.4%]), *K. pneumoniae* (143 [19.4%]), *A. baumannii* (56 [7.6%]), *P. aeruginosa* (50 [6.8%]), and *S. aureus* (45 [6.1%]). One *K. pneumoniae* subsp. *ozaenae* isolate was pooled with *K. pneumoniae* for species-composition modeling. The complete annual species inventory is presented in eTable 2, and supplementary Fig 1 shows annual pathogen proportions.

Across the admission-level pathogen groups in Table 1, GNB accounted for 483 admissions, including 378 with Enterobacterales and 105 with non-fermenting organisms. GPC accounted for 187 admissions (Table 1). ICU sampling was more frequent among admissions with non-fermenting GNB than among those with Enterobacterales or GPC (31.4% vs 16.7% and 16.0%, respectively). Admissions with non-fermenting organisms also had longer median hospital stays (26 vs 18 and 15 days), longer intervals from admission to culture (7 vs 4 and 3 days), and a higher proportion of hospital-onset cultures (>2 days after admission) (66.7% vs 56.9% and 51.3%).

### Antimicrobial Susceptibility

Species-specific non-susceptibility rates are reported in eTable 3 and displayed in supplementary Fig 2. Carbapenem non-susceptibility was highest in *A. baumannii* (imipenem, 95.9%; meropenem, 88.2%). The corresponding rates were 44.6% and 48.2% in *K. pneumoniae*, 46.7% and 34.7% in *P. aeruginosa*, and 1.7% and 1.8% in *E. coli*. Ciprofloxacin non-susceptibility was 90.2% in *A. baumannii*, 58.5% in *K. pneumoniae*, 47.2% in *E. coli*, and 24.5% in *P. aeruginosa*.

Among GNB evaluable for the phenotype, 26.0% met DTR criteria. Species-specific DTR rates were 75.5% in *A. baumannii*, 43.8% in *K. pneumoniae*, 14.3% in *P. aeruginosa*, 9.1% in *Enterobacter cloacae*, and 1.4% in *E. coli*. Among GPC, MRSA was identified in 24 of 44 evaluable *S. aureus* isolates (54.5%). All 45 *S. aureus* isolates tested against vancomycin were susceptible. Linezolid non-susceptibility occurred in 1 of 42 isolates (2.4%); confirmatory manual or repeat automated testing details were not available for this isolate. None of the 25 isolates tested against daptomycin were non-susceptible. Vancomycin non-susceptibility occurred in 1 of 14 *Enterococcus faecalis* isolates (7.1%) and 5 of 21 *Enterococcus faecium* isolates (23.8%). Trimethoprim-sulfamethoxazole non-susceptibility was 50.3% in *E. coli*, 50.7% in *K. pneumoniae*, and 59.6% in *A. baumannii*.

### Temporal Trends

#### Pathogen Group Trends

When assessed as proportions of all bacterial isolates, Enterobacterales showed no significant overall change during the study period (AAPC, 1.1%; 95% CI, -1.0 to 3.2), nor did non-fermenting GNB (AAPC, 5.0%; 95% CI, -0.2 to 10.3). In contrast, the proportion of GPC decreased (AAPC, -4.8%; 95% CI, -8.0 to -1.6) (Table 2). Fig 2 displays the GPC trend among all isolates and, separately, Enterobacterales as a proportion of GNB.

**Fig 2.**
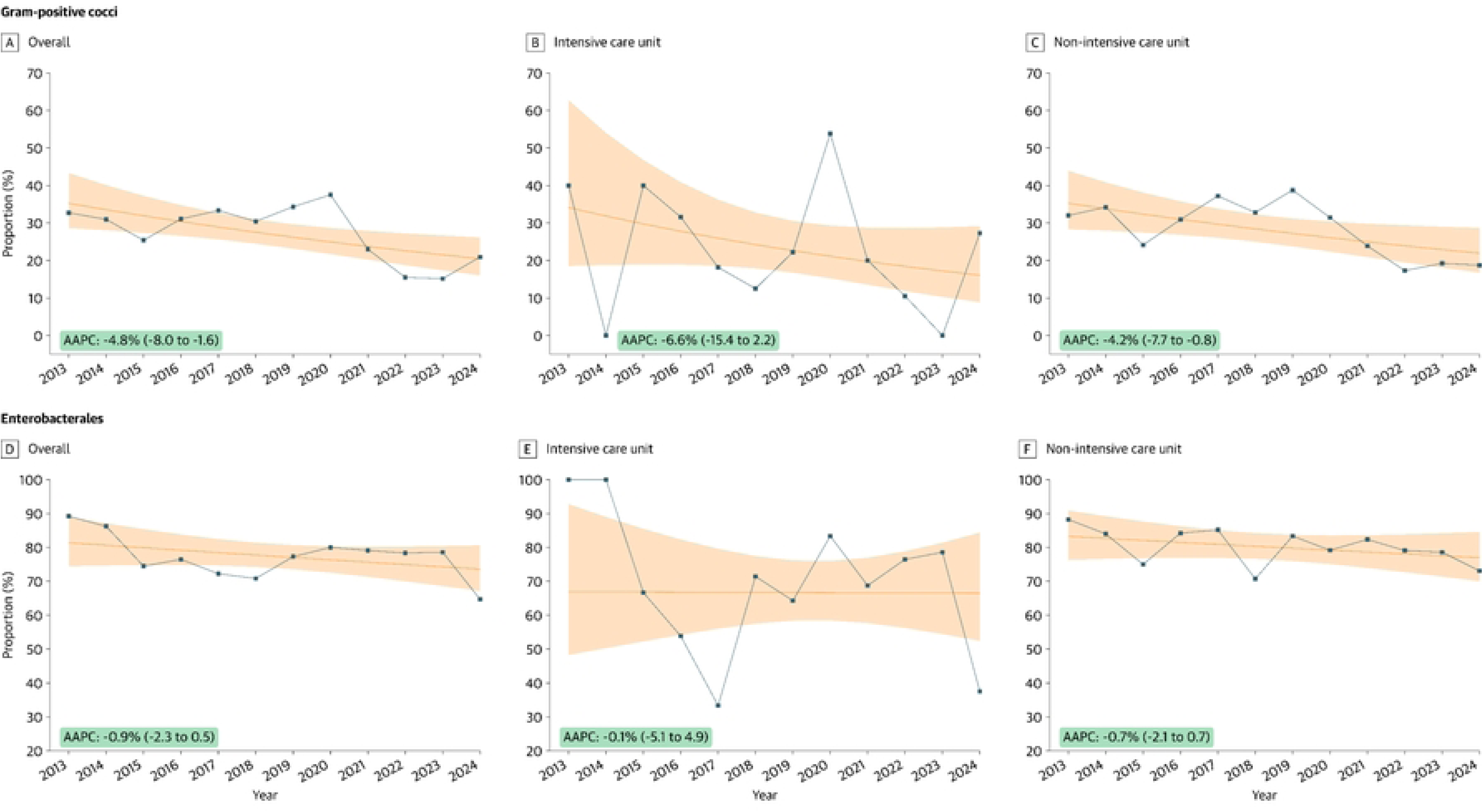
Temporal trends in pathogen composition. Annual proportions of gram-positive cocci among all sterile body fluid bacterial isolates and Enterobacterales among gram-negative bacilli, 2013-2024. Points denote observed annual proportions; fitted lines and shaded bands denote the selected binomial-regression trend and its 95% CI. Panels use independent y-axis scales; series should be compared using the annotated AAPC and 95% CI, not by panel height.

**Table 2.**
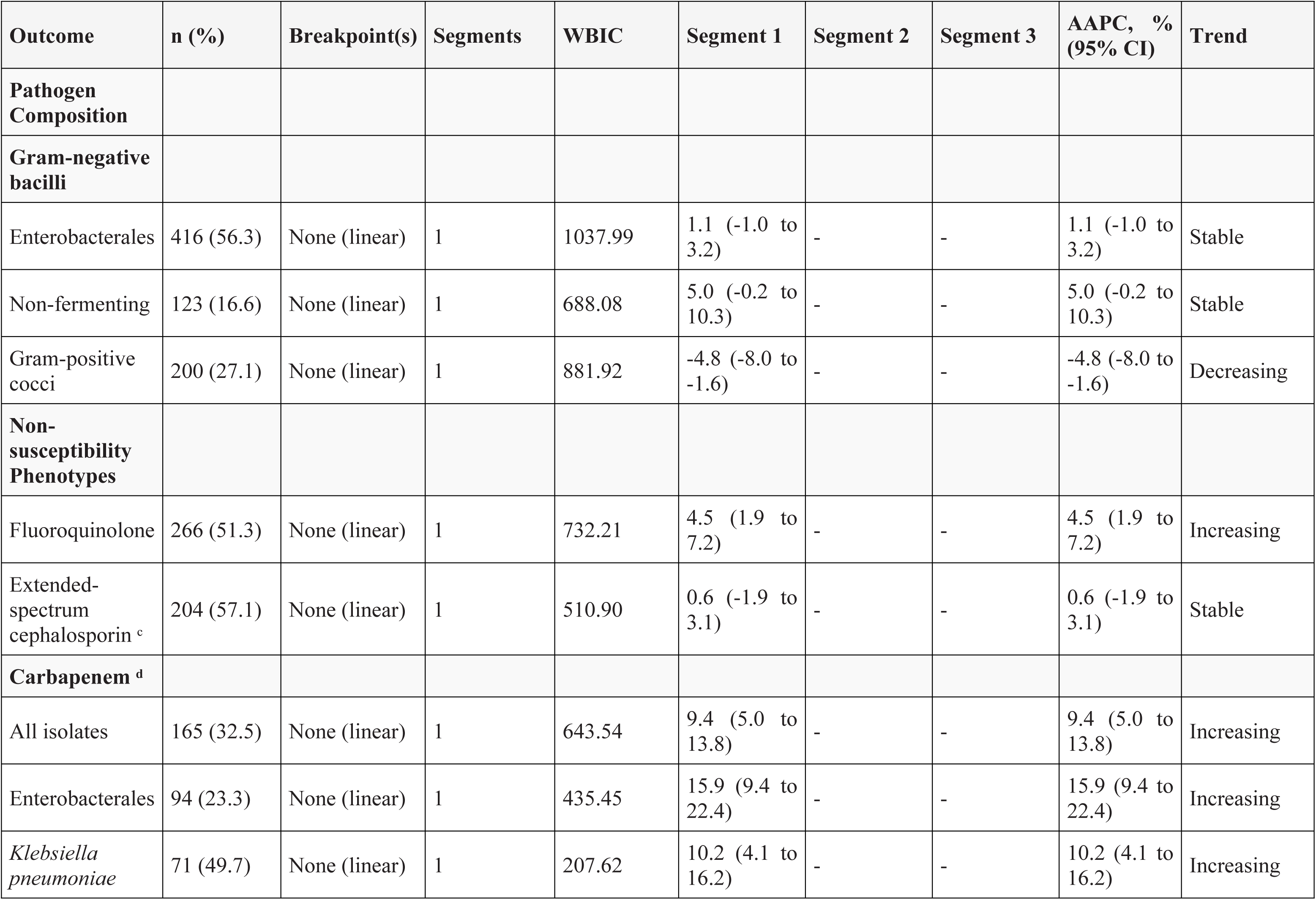
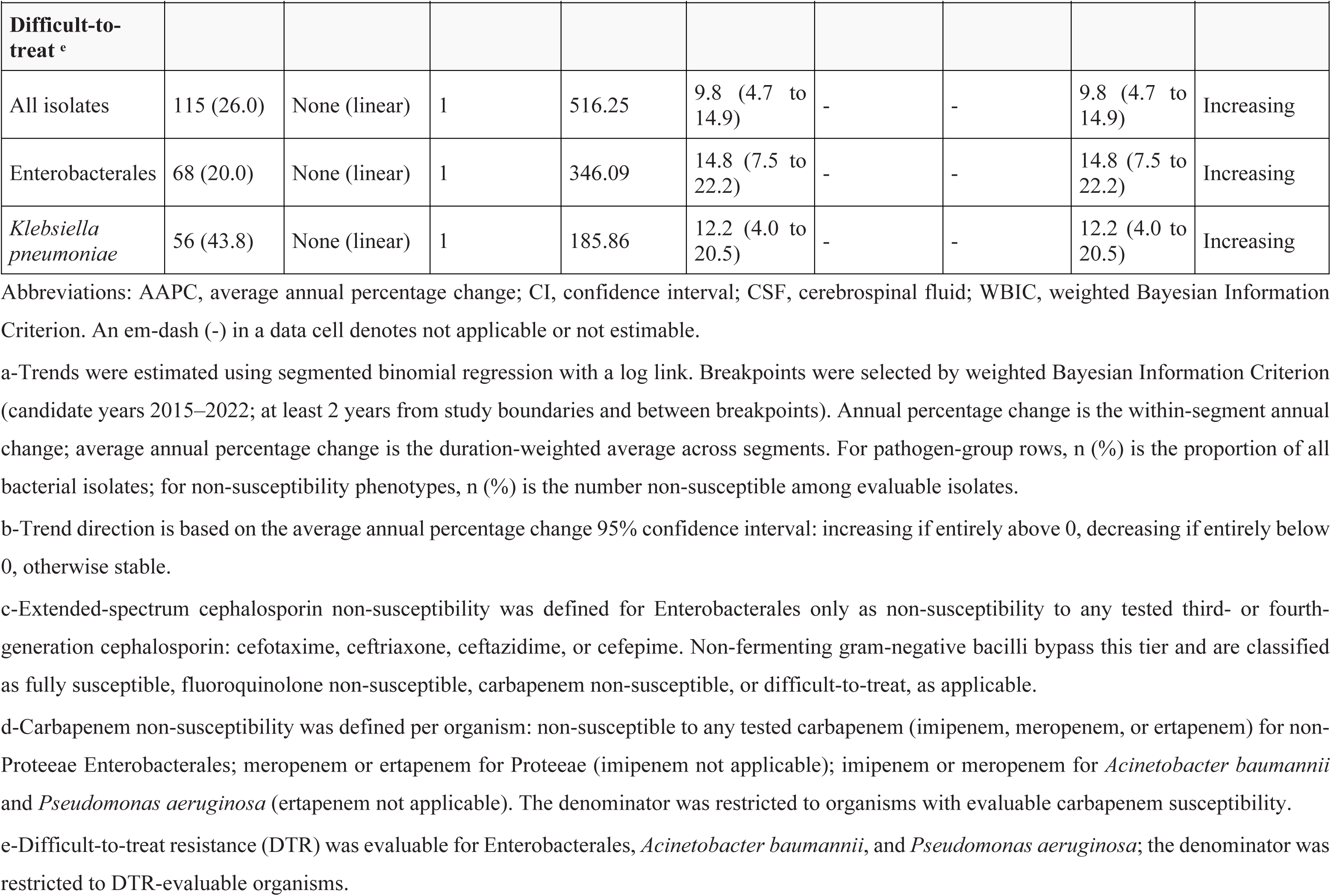
Temporal Trends in Pathogen Composition and Non-susceptibility Phenotypes Among Non-CSF Sterile Body Fluid Bacterial Isolates, 2013–2024.

| **Outcome** | **n (%)** | **Breakpoint(s)** | **Segments** | **WBIC** | **Segment 1** | **Segment 2** | **Segment 3** | **AAPC, % (95% CI)** | **Trend** |
|---|---|---|---|---|---|---|---|---|---|
| **Pathogen Composition** |  |  |  |  |  |  |  |  |  |
| **Gram-negative bacilli** |  |  |  |  |  |  |  |  |  |
| Enterobacterales | 416 (56.3) | None (linear) | 1 | 1037.99 | 1.1 (-1.0 to 3.2) | - | - | 1.1 (-1.0 to 3.2) | Stable |
| Non-fermenting | 123 (16.6) | None (linear) | 1 | 688.08 | 5.0 (-0.2 to 10.3) | - | - | 5.0 (-0.2 to 10.3) | Stable |
| Gram-positive cocci | 200 (27.1) | None (linear) | 1 | 881.92 | -4.8 (-8.0 to -1.6) | - | - | -4.8 (-8.0 to -1.6) | Decreasing |
| **Non-susceptibility Phenotypes** |  |  |  |  |  |  |  |  |  |
| Fluoroquinolone | 266 (51.3) | None (linear) | 1 | 732.21 | 4.5 (1.9 to 7.2) | - | - | 4.5 (1.9 to 7.2) | Increasing |
| Extended-spectrum cephalosporin<sup>c</sup> | 204 (57.1) | None (linear) | 1 | 510.90 | 0.6 (-1.9 to 3.1) | - | - | 0.6 (-1.9 to 3.1) | Stable |
| **Carbapenem<sup>d</sup>** |  |  |  |  |  |  |  |  |  |
| All isolates | 165 (32.5) | None (linear) | 1 | 643.54 | 9.4 (5.0 to 13.8) | - | - | 9.4 (5.0 to 13.8) | Increasing |
| Enterobacterales | 94 (23.3) | None (linear) | 1 | 435.45 | 15.9 (9.4 to 22.4) | - | - | 15.9 (9.4 to 22.4) | Increasing |
| *Klebsiella pneumoniae* | 71 (49.7) | None (linear) | 1 | 207.62 | 10.2 (4.1 to 16.2) | - | - | 10.2 (4.1 to 16.2) | Increasing |
| **Difficult-to-treat<sup>e</sup>** |  |  |  |  |  |  |  |  |  |
| All isolates | 115 (26.0) | None (linear) | 1 | 516.25 | 9.8 (4.7 to 14.9) | - | - | 9.8 (4.7 to 14.9) | Increasing |
| Enterobacterales | 68 (20.0) | None (linear) | 1 | 346.09 | 14.8 (7.5 to 22.2) | - | - | 14.8 (7.5 to 22.2) | Increasing |
| *Klebsiella pneumoniae* | 56 (43.8) | None (linear) | 1 | 185.86 | 12.2 (4.0 to 20.5) | - | - | 12.2 (4.0 to 20.5) | Increasing |

Abbreviations: AAPC, average annual percentage change; CI, confidence interval; CSF, cerebrospinal fluid; WBIC, weighted Bayesian Information Criterion. An em-dash (-) in a data cell denotes not applicable or not estimable.
a-Trends were estimated using segmented binomial regression with a log link. Breakpoints were selected by weighted Bayesian Information Criterion (candidate years 2015–2022; at least 2 years from study boundaries and between breakpoints). Annual percentage change is the within-segment annual change; average annual percentage change is the duration-weighted average across segments. For pathogen-group rows, n (%) is the proportion of all bacterial isolates; for non-susceptibility phenotypes, n (%) is the number non-susceptible among evaluable isolates.
b-Trend direction is based on the average annual percentage change 95% confidence interval: increasing if entirely above 0, decreasing if entirely below 0, otherwise stable.
c-Extended-spectrum cephalosporin non-susceptibility was defined for Enterobacterales only as non-susceptibility to any tested third- or fourth-generation cephalosporin: cefotaxime, ceftriaxone, ceftazidime, or cefepime. Non-fermenting gram-negative bacilli bypass this tier and are classified as fully susceptible, fluoroquinolone non-susceptible, carbapenem non-susceptible, or difficult-to-treat, as applicable.
d-Carbapenem non-susceptibility was defined per organism: non-susceptible to any tested carbapenem (imipenem, meropenem, or ertapenem) for non-Proteeae Enterobacterales; meropenem or ertapenem for Proteeae (imipenem not applicable); imipenem or meropenem for *Acinetobacter baumannii* and *Pseudomonas aeruginosa* (ertapenem not applicable). The denominator was restricted to organisms with evaluable carbapenem susceptibility.
e-Difficult-to-treat resistance (DTR) was evaluable for Enterobacterales, *Acinetobacter baumannii*, and *Pseudomonas aeruginosa*; the denominator was restricted to DTR-evaluable organisms.

Among the modeled species, *K. pneumoniae* increased overall (AAPC, 7.3%; 95% CI, 0.8 to 13.8). Its selected model included a 2022 breakpoint, with an increase before the breakpoint and a decline thereafter. No significant overall trend was observed for *E. coli* (AAPC, -1.7%; 95% CI, -5.8 to 2.5), *A. baumannii* (AAPC, 4.9%; 95% CI, -2.5 to 12.2), or *P. aeruginosa* (AAPC, 3.2%; 95% CI, -6.3 to 12.6). Staphylococci other than *S. aureus* decreased (AAPC, -6.6%; 95% CI, -11.6 to -1.6). *S. aureus* and enterococci did not meet the prespecified feasibility criteria for trend modeling (supplementary Fig 1; supplementary Fig 3; eTable 4).

#### Non-susceptibility Phenotypes

Fluoroquinolone non-susceptibility, present in 51.3% of evaluable isolates, increased during the study period (AAPC, 4.5%; 95% CI, 1.9 to 7.2). Carbapenem non-susceptibility (32.5%) also increased (AAPC, 9.4%; 95% CI, 5.0 to 13.8), as did DTR (26.0%; AAPC, 9.8%; 95% CI, 4.7 to 14.9). Extended-spectrum cephalosporin non-susceptibility among Enterobacterales was common (57.1%) but showed no significant trend (AAPC, 0.6%; 95% CI, -1.9 to 3.1) (Table 2; supplementary Fig 4). MRSA (24 of 44 evaluable isolates [54.5%]) and VRE (6 of 41 [14.6%]) did not meet the prespecified minimum of 100 evaluable isolates and therefore were not modeled over time (eTable 4). An in-hospital mortality feasibility assessment for candidate non-susceptibility exposure frameworks (e.g., DTR vs non-DTR) did not meet the prespecified minimum-event threshold and was therefore not modeled (eTable 4).

Among Enterobacterales, carbapenem non-susceptibility was 23.3% and increased over time (AAPC, 15.9%; 95% CI, 9.4 to 22.4). The corresponding prevalence among *K. pneumoniae* was 49.7%, with an AAPC of 10.2% (95% CI, 4.1 to 16.2). Carbapenem non-susceptibility was also common in *A. baumannii* (88.7%; 47 of 53) and *P. aeruginosa* (48.0%; 24 of 50), but neither species-specific series met the feasibility criteria for trend estimation. For A. baumannii, imipenem and meropenem non-susceptibility were assessed among 49 and 51 evaluable isolates, respectively; the composite carbapenem non-susceptibility rate (47 of 53 evaluable isolates) reflects isolates tested against at least one applicable carbapenem.

DTR increased among Enterobacterales (20.0%; AAPC, 14.8%; 95% CI, 7.5 to 22.2) and *K. pneumoniae* (43.8%; AAPC, 12.2%; 95% CI, 4.0 to 20.5). DTR was present in 40 of 53 *A. baumannii* isolates (75.5%) and 7 of 49 *P. aeruginosa* isolates (14.3%); neither series met the feasibility criteria for temporal modeling. eTable 5 provides the selected models and segment-specific estimates for all modeled series.

#### Subgroup Trends

No statistically significant between-stratum difference in AAPC was identified (eTable 4). Comparisons by sex were feasible for the Enterobacterales and GPC composition trends, the *E. coli* and *K. pneumoniae* composition trends, and the fluoroquinolone, extended-spectrum cephalosporin, and carbapenem non-susceptibility trends. Comparisons by ICU status were feasible for the Enterobacterales composition trend and the fluoroquinolone, extended-spectrum cephalosporin, carbapenem, and DTR trends.

## Discussion

In this 12-year culture-based surveillance study of non-CSF sterile body fluid bacterial isolates from hospitalized patients in southern Saudi Arabia, GNB accounted for nearly three-quarters of isolates, with *E. coli* and *K. pneumoniae* the dominant species. Several clinically important non-susceptibility phenotypes were common. Fluoroquinolone non-susceptibility, carbapenem non-susceptibility, and DTR increased over time, whereas extended-spectrum cephalosporin non-susceptibility among Enterobacterales was common but did not show a significant temporal trend. GPC decreased as a proportion of isolates, and no significant differences in temporal trends were detected by sex or ICU status among feasible subgroup comparisons.

The predominance of GNB is consistent with the specimen mix, in which abdominal aspiration and other non-CSF sterile body fluid sources were frequent. The high burden of non-susceptibility among *K. pneumoniae* and *A. baumannii* aligns with broader Saudi and global concerns regarding resistant GNB [3,5]. These findings extend recent Saudi surveillance reports documenting substantial resistance in *A. baumannii* and *P. aeruginosa* by showing that similar gram-negative resistance concerns are present in non-CSF sterile body fluid isolates, a specimen category less often separated from blood or urine surveillance [3–5]. The particularly high carbapenem non-susceptibility and DTR proportions observed in *A. baumannii* are consistent with the organism’s recognized priority status and limited treatment options, although this study did not include molecular resistance testing and therefore cannot distinguish carbapenemase-mediated resistance from other mechanisms [2,5].

These findings are broadly consistent with regional carbapenem-resistance trends reported in a 12-year Enterobacterales surveillance study from the United Arab Emirates and with recent Swiss respiratory-pathogen surveillance data showing higher carbapenem-resistant *Enterobacterales*, *P. aeruginosa*, and *Acinetobacter* incidence in 2016-2024 than in 2007-2015 despite lower third-generation cephalosporin-resistant Enterobacterales incidence [18,19]. Notably, the 20.0% DTR prevalence among Enterobacterales in this cohort exceeds the lower Enterobacterales DTR rates reported in a recent ESKAPE analysis from a tertiary hospital in Mexico, suggesting a comparatively high burden of multidrug non-susceptibility in this sterile-fluid population and warranting confirmation with molecular resistance-mechanism data [20].

The increasing carbapenem non-susceptibility and DTR trends are important for stewardship because they suggest that resistance affecting first-line gram-negative treatment options worsened over the observation period. The DTR framework complements traditional single-agent susceptibility summaries by identifying isolates non-susceptible across multiple first-line classes [12]. Compared with bloodstream-focused DTR literature, the high DTR prevalence in this sterile-fluid surveillance study reinforces that multidrug non-susceptibility is not limited to bacteremia and may affect cultures used to guide source-specific management [12]. In the present study, the increase in DTR was most evident for Enterobacterales and *K. pneumoniae*, which may have implications for empiric-therapy pathways when hospitalized patients are suspected to have infection involving sterile body fluids. However, because the study population was defined by culture source and organism recovery rather than adjudicated infection, these findings should guide surveillance and stewardship review rather than be interpreted as direct treatment-effect evidence.

The decline in GPC proportions should also be interpreted cautiously. Changes in organism proportions can reflect changing patient mix, specimen acquisition practices, clinical services, infection-prevention practices, antimicrobial exposure, or laboratory workflows, and this study was not designed to attribute the trend to a specific cause. Similarly, the lack of significant subgroup differences by sex or ICU status does not imply equivalence; several organism-specific and phenotype-specific subgroup analyses were infeasible because of prespecified event-count gates.

This study has several strengths. It used a defined surveillance census over 12 annual observations, applied a prespecified 14-day patient-species deduplication window, distinguished admission-level baseline characteristics from isolate-level microbiology, and used explicit reportability rules to avoid presenting intrinsically non-susceptible or noninterpretable organism-antibiotic pairs as empirical resistance estimates. The segmented trend approach allowed for non-linear temporal patterns while preserving prespecified feasibility criteria.

Limitations are also important. This was a single-center retrospective study and may not generalize to other Saudi regions or hospitals. The analysis was culture-based and did not adjudicate clinical infection, contamination, source control, severity, or appropriateness of antimicrobial therapy. Raw MIC values were unavailable, so historical interpretations could not be reclassified; breakpoint changes over time may have influenced trend estimates. No molecular testing was available to confirm resistance mechanisms. Susceptibility denominators varied by organism and antimicrobial, and several GPC and organism-specific trend analyses were not modeled because they failed feasibility thresholds. Finally, 2024 data ended on August 27 after the electronic health record transition, so annual 2024 estimates reflect a partial year.

## Conclusion

Among hospitalized patients with non-CSF sterile body fluid bacterial isolates at a tertiary center in southern Saudi Arabia, GNB predominated and clinically important gram-negative non-susceptibility phenotypes increased over 12 years. These findings support continued local surveillance, specimen-specific antibiogram review, and stewardship attention to resistant GNB, particularly *K. pneumoniae* and *A. baumannii*, while recognizing that culture-based surveillance does not establish clinical infection or treatment outcomes.

## Data Availability

Data cannot be shared publicly because they contain sensitive clinical and hospital admission records from Aseer Central Hospital and are subject to ethical and patient privacy restrictions imposed by the Aseer Health Cluster Institutional Review Board (IRB No. F2-2-2025). Deidentified minimal datasets are available upon reasonable request to the Aseer Health Cluster Institutional Review Board (Email: [insert IRB/institutional email]) for researchers who meet the criteria for access to confidential data.

## Acknowledgements

The authors gratefully acknowledge Aseer Central Hospital, Abha, Saudi Arabia, for facilitating data collection and laboratory services, and the College of Medicine, King Khalid University, Abha, Saudi Arabia, for its academic and research support for funding this work through Small Research Projects funding under grant number RGP1/289/46. The authors would also like to extend the acknowledgment for Princess Nourah bint Abdulrahman University Researchers Supporting Project (PNURSP2026R968), Princess Nourah bint Abdulrahman University, Riyadh, Saudi Arabia.

